# Adoption of Group Antenatal Care as the predominant model of facility-based ANC: A mixed methods implementation study of feasibility, acceptability, and effectiveness in Machakos County, Kenya

**DOI:** 10.64898/2026.12.27.26371571

**Authors:** Melanie Olum, Abel Mokua, Jefferson Mwaisaka, Patricia Owira, Rhoda Njeru, Samuel Mwaura, Daniel Muli, Faith Mutisya, Anne Hyre, Lisa Noguchi, Pooja Sripad, Stephanie Suhowatsky

## Abstract

A trial on Group Antenatal Care (G-ANC) as an alternative service delivery model in Machakos County, Kenya (2016-2018), providing care in cohorts of up to 15 pregnant women, found increased satisfaction and ANC attendance. County management wanted to provide G-ANC as the predominant ANC service delivery model to expand access for all pregnant women.

A mixed methods implementation study was therefore designed to assess adoption, feasibility, acceptability and effectiveness of G-ANC as the predominant model of ANC in 12 of the 275 health facilities in Machakos County, Kenya. Selected facilities represented all sub-counties and a mix of public health centers and hospitals. Facility monthly ANC1 client volumes were used to identify high volume facilities to determine if volumes affected feasibility and effectiveness. Quantitative data were collected pre-intervention (2022–2023) and during 21 months of implementation, while qualitative data came from interviews (n=48) at midline and endline. Quantitative data were analyzed descriptively, and qualitative transcripts thematically.

All facilities adopted G-ANC as the predominant service delivery model. Adoption required organizational adjustments such as new staff schedules, creating sufficient meeting space, and changes in provider behaviors. It was enabled by factors such as positive provider attitudes and desire to offer quality care. Feasibility varied, and 5 of 12 facilities formed >65% of expected cohorts (range 16–100%). A total of 71% of all ANC1 clients were enrolled into G-ANC cohorts, 84% of those enrolled attended at least one G-ANC meeting, but only 17% attended three or more meetings. No significant change was reported in ANC4 attendance with an average monthly ANC4 caseload of 443.0 in the pre-intervention period vs. 593.8 during implementation (p=0.353). ANC8 average monthly caseload remained low but increased significantly (ANC8: 1.5 pre-vs. 21.2, p=0.039), driven largely by high volume facilities (HVF) (p=0.04).

The G-ANC model was viewed by healthcare providers and county managers as feasible, acceptable and effective. Lower-than-expected G-ANC retention and stagnant ANC4 rates however, highlight the need to explore patient perspectives and care-seeking behaviors to refine the model.

## Introduction

Quality woman-centered antenatal care (ANC) provides women a positive pregnancy experience, promotes healthy behaviors, and detects and manages conditions to reduce complications during pregnancy and childbirth [1]. ANC includes education and counseling on pregnancy danger signs, birth preparedness, family planning, and nutrition [2]. The World Health Organization (WHO) increased the minimum number of ANC visits from four to eight in 2016 to reduce perinatal deaths and improve the experience of care [1]. Globally, 69% of pregnant women receive four ANC visits (i.e., ANC4), which is similar to 66% coverage in Kenya [3]. Coverage of eight ANC contacts (i.e. ANC8) in sub-Saharan Africa is estimated at 8% and 4% in Kenya [4].

ANC uptake, timing, and frequency are affected by socioeconomic/employment status, education (of mother and partner), marital status, and age where older women are less likely to attend ANC visits due to perceived familiarity with pregnancy experiences [4,5]. Women are more likely to discontinue ANC if they have an unsupportive partner, have had previous pregnancies, and perceive that services are expensive [5]. Pregnant women’s uptake of routine ANC services is influenced by their belief that ANC will be a positive experience, accessible, affordable, and of high quality [6]. Women seek personalised, supportive and respectful care, with sufficient time from healthcare providers when needed [6]. Continued ANC contacts depend on women’s experience during the first ANC contact [6] is a need to better meet Women’s needs for a positive experience in ANC is increasingly relevant to improve the quality of ANC contacts and increase ANC attendance [7].

Group antenatal care (G-ANC) is a highly participative woman-centered ANC model in which 8 to 15 women of similar gestational age are voluntarily enrolled at their first ANC contact (i.e., ANC1) into a group (cohort) based on gestational age (GA) to receive subsequent ANC together in scheduled meetings throughout pregnancy [7]. Clinical care is the same standard of care as individual ANC, but G-ANC additionally includes facilitated women-led discussions, self-assessments of vital signs, and group interactions to empower women and transform traditional provider-client power structures [1]. WHO recommends G-ANC as a health systems intervention in the context of rigorous research [1].

Studies on G-ANC in sub-Saharan Africa, including Kenya, have reported positive associations with increased ANC attendance, including ANC8; improved client satisfaction; improved health literacy; improved quality of care; and improved provider satisfaction [8–10]. Women attending G-ANC receive higher quality of care and are significantly more likely to attend ANC four or more times (i.e., ANC4+) [3]. Improved relationships and interactions between women and providers resulting from G-ANC were reported in Kenya [9].

G-ANC was introduced in a cluster-randomized controlled trial in Machakos County, Kenya in 2016–2018 and found similar positive outcomes [7] which led to the inclusion of G-ANC in Kenya’s National Guidelines for Quality Obstetrics and Perinatal Care (2022) [11] and the Maternal and Neonatal Health Continuum of Care Training Package [14]. One study intervention facility continued to provide G-ANC post-study and adopted it as the standard of care for all ANC clients, which became known as “the predominant model”. The County Health Management Team (CHMT) then sought to support other public health facilities to adopt G-ANC as a predominant model for routine ANC services to increase availability of G-ANC, improve the quality of care, and increase ANC attendance (e.g., ANC4, ANC8). It was unknown whether the predominant model would be feasible in other facilities, especially facilities with high ANC client volumes.

To date, no studies have explored adoption of G-ANC as the predominant ANC service delivery model, where all new ANC clients are offered G-ANC as the routine standard of care. International Centre for Reproductive Health (ICRHK) and Jhpiego conducted a study to evaluate the feasibility, acceptability, and effectiveness of adopting G-ANC as the predominant ANC model in 12 facilities in Machakos County. Adoption, in this study, refers to the potential of facilities to take up G-ANC as a predominant model for routine ANC and sustain it over time [13]. Average monthly ANC1 client volumes were used to categorize public health facilities as low-to-moderate volume facilities (LMVFs) and high-volume facilities (HVFs) based on a threshold of under/over 70 ANC1 clients per month. Detailed study objectives and research questions are described in the study protocol paper [13].

## Methods

### Study Design

This mixed-methods implementation research was conducted to assess the adoption of Group Antenatal Care (G-ANC) as the predominant model of ANC. Quantitative data were collected in 2022–2023 for a baseline period (March 2021 and February 2022, 12 months of service statistics before intervention) and during the implementation period (March 2022 to November 2023, 21 months). Data sources included: monthly data abstraction of health services data in aggregate from ANC registers; data in aggregate for each G-ANC cohort from G-ANC intervention registers; and a facility monitoring tool to collect information on facility-level changes. Key informant interviews and focus group discussions were conducted among women attending G-ANC, healthcare providers, and health managers at midline (March 2023) and at the study’s conclusion (December 2023), then analyzed using descriptive statistical methods. surveys and focus group discussions (n=4) with pregnant women attending G-ANC, key informant interviews (n=48) with health care providers and county health managers, and process documentation. This paper presents findings from the healthcare providers’ perspectives, process documentation and analysis of monthly ANC data and G-ANC attendance data, in aggregate by cohort. Project reports and process documentation captured intervention inputs and facility-level changes, such as staff reallocation and modifications to the G-ANC model. Further methodological details are provided in the protocol paper [13].

### Study Setting

The study was conducted in Machakos County in eastern Kenya, adjacent to the capital city Nairobi. Its population of 1.4 million [12] mainly practices subsistence agriculture. It ranks 11 of 47 counties for the Human Development Index (2022). Machakos has eight sub-counties and 11 administrative divisions. The CHMT oversees the health system, along with sub-county coordinators. ANC services are provided at health clinics (Level 3), health centers and sub-district hospitals (Level 4), and one district hospital (Level 5).

### Sample Size and Recruitment

Twelve health facilities were purposively selected in consultation with the CHMT from the 275 public and private facilities reporting ANC data in 2020. Study facilities accounted for 4.5% of the total ANC1 clients reported in the county in 2020. Facility selection criteria included geographical representation across the eight sub-counties in Machakos (i.e., at least one facility in each sub-county) and a sample of public health centers and hospitals with different monthly ANC1 client volumes. Facilities were classified into two categories: low-to-moderate volume facilities (LMVFs) if <70 ANC1 clients per month); and high-volume facilities (HVFs) with ≥70 ANC1 clients per month. Seven LMVFs (all health centers) and five HVFs (two hospitals, three health centers) participated, categorized into one Level 5, three Level 4, five Level 3 and three Level 2 facilities. Participants for the qualitative component were recruited from the study facilities. Healthcare providers and health managers were recruited through coordination with the CHMT for key informant interviews to explore perspectives of feasibility, acceptability and perceived effectiveness. Healthcare providers and managers –including health workers (HWs) that comprise midwives, nurses and or clinical care providers, sub-county health officials (SCHOs), and deputy directors of nursing services (DDNS)– were purposively selected from the study facilities (LMVFs and HVFs) and at the county level (CL), with approximately two participants per facility involved in G-ANC implementation. Twenty-four informant interviews (KIIs) were conducted at midline and endline (totaling to 48 KIIs).

### Intervention Adaptation and Implementation

The G-ANC eight-contact model includes the first individual visit (i.e., often called the booking or intake visit, recorded as ANC1 in the register) plus seven G-ANC meetings beginning in the second trimester. Meetings are monthly and then every two weeks towards the end of the third trimester. The model includes facilitated, participatory discussions on topics most relevant to the stage of pregnancy. Three main components of G-ANC were retained: building peer support; conducting clinical assessments including self-assessments; and using a participatory facilitated learning approach. G-ANC cohorts are created by ANC providers and enroll 8-15 women who will be 16-20 weeks GA at the first meeting. The model meeting schedule, timing and content are described in the protocol paper [13]. Meetings are facilitated by two ANC providers, trained on G-ANC.

Cohorts were planned in advance based on the date of the first meeting, so ANC providers could enroll women to the appropriate cohort. Enrollment at ANC1 is based on gestational age (GA). ANC1 clients under 20 weeks GA are enrolled in new cohorts that started from Meeting 1. The Machakos CHMT implementation guidance allowed new ANC clients greater than 20 weeks GA could be added to existing cohorts, joining at later meetings based on their GA (i.e., a woman at 24-28 weeks GA would be added to a cohort scheduled for Meeting 2). Providers referred to this enrollment process as assigning women to their “rightful cohort”.

The G-ANC intervention was reviewed for implementation as a predominant model through a series of co-design workshops conducted in January 2022, led by the Machakos CHMT, and involving facility staff and Jhpiego technical staff. The workshops mapped resources and discussed necessary adaptations to the G-ANC model to ensure feasibility as the predominant model. Facility managers and ANC providers in study facilities were given the flexibility to adapt enrollment and cohorting processes as needed. Study facilities received the revised materials (such as facilitator guides, self-assessment cards, and G-ANC cohort tracker to enroll women in cohorts and track attendance), G-ANC meeting supplies, and equipment (e.g., blood pressure devices, scales).

County trainers and sub-county mentors were oriented over three days on the updated G-ANC materials and training/mentoring approaches for G-ANC in February 2022. They then trained, with study team support, selected ANC healthcare providers from the 12 facilities who worked in the Maternal and Child Health (MCH) departments and did not rotate to other units. Those previously trained on G-ANC received a three-day refresher on facilitation skills and other providers new to G-ANC were trained for five days. On-the-job training (OJT) on G-ANC was conducted for ANC providers at study facilities who were on leave during the initial training, transferred into a study facility, or hired later.

Following the trainings, facility staff adopted G-ANC as the predominant ANC service delivery model using existing government-administered resources and contextualized to fit local conditions. Sub-county mentors and county trainers, including reproductive health coordinators, provided need-based supervision and mentorship to ANC providers and facility staff in the study facilities.

Study facilities were encouraged to plan and schedule sufficient numbers of cohorts, enroll as many ANC1 clients into G-ANC as possible, and schedule and conduct G-ANC meetings for each cohort per the model schedule. Facilities were given guidance on the expected number of new cohorts to form each month, based on the baseline average ANC1 caseload monthly average and assuming 15 ANC1 clients per cohort. The expected number was general guidance, and not adjusted for the proportion of women who might not be interested in G-ANC, not planning to continue ANC at this facility or those starting ANC over 20 weeks GA (unknown because ANC1 data in KHIS/DHIS2 is not disaggregated by GA). Quarterly review meetings were convened by the CHMT and study team with sub-county and study facility staff to review data trends for each facility, discuss challenges, share lessons learned, and agree on changes that would improve implementation.

### Data Analysis

Quantitative data were analyzed using descriptive statistical methods to provide insights into the key study outcomes, focusing on G-ANC cohort formation, enrollment, and G-ANC attendance at the participating health facilities. Descriptive statistics, such as frequencies and percentages, were used throughout the study period to summarize data related to the number of: women enrolled in G-ANC; cohorts formed; G-ANC meetings conducted; and women attending G-ANC meetings (in aggregate). Analysis was conducted using Microsoft Excel software, and results were presented in tables to facilitate interpretation. Triangulation of quantitative findings with qualitative data was performed to provide deeper insights and highlight patterns, contradictions, or challenges related to the implementation of G-ANC as the predominant model of ANC.

All qualitative interviews were transcribed verbatim, translated into English, coded and analyzed thematically using Dedoose Version 9.0.17 [14]. Two analysts read through all the transcripts independently to search for meanings and patterns and familiarize themselves with the data. Analysts then developed codes from the data, identified important statements from the transcripts, and labelled them to guide in developing themes. Following theme development, the analysts reviewed the coded data extracts from each theme for coherence and consistency. Quotations from the study participants have been used to characterize issues and themes that emerged from the data.

The analytic framework organizes findings by key thematic areas based on the study objectives assessing the feasibility, acceptability, and effectiveness of G-ANC as a predominant model Table 1. Quantitative and qualitative results were triangulated to explore congruent or contradictory findings.

**Table 1.** Analysis approach for the three study domains.

| **Measure** | **Thematic area** | **Perspectives/level** |
|---|---|---|
| Section 1. Feasibility<br>(maintaining fidelity while adapting to context) | 1.1. Healthcare provider capabilities<br>1.2. Infrastructure and supplies<br>1.3. Facility G-ANC scheduling of meetings<br>1.4. Penetration: Cohort formation, registration (enrollment), and completion | Facility level<br>Sub-county/county health system level |
| Section 2. Acceptability (Satisfaction and commitment) | 2.1. Provider motivation, commitment, and satisfaction<br>2.2. County, sub-county and facility level leadership and commitment | Facility level<br>Sub-county/county health system level |
| Section 3. Effectiveness | 3.1. G-ANC attendance (retention) (i.e., completion of 7 meetings)<br>3.2. Number of ANC visits<br>3.3. ANC attendance outcomes: ANC4, ANC8 | Facility level |

### Ethical Considerations

Ethical approval was obtained from AMREF (ESRC P1219/2022), NACOSTI (License No: NACOSTI/P/22/19555), and Johns Hopkins Bloomberg School of Public Health (IRB No. 21094). Written informed consent was obtained from all participants. Confidentiality was strictly maintained throughout the study.

## Results

Results are reported by three domains: feasibility; acceptability; and effectiveness Table 1. Feasibility draws on facility and county health system perspectives around G-ANC adoption at the facility level. Acceptability draws on perceptions of the implementation process, including commitment and ownership. Effectiveness was measured by completion of G-ANC meetings and facility-level changes in ANC4 and ANC8 uptake.

### 1. Feasibility

Qualitative and quantitative data show that G-ANC as the predominant model was feasible to adopt with necessary changes to provider capabilities, infrastructure and scheduling. Feasibility was further observed in cohort formation, enrollment and retention, though with some notable challenges.

#### 1.1 Healthcare provider capabilities

At the baseline, 37 healthcare providers, mainly nurse-midwives, from the 12 study facilities were trained: 24 receiving the five-day off-site G-ANC training, and 13 with prior G-ANC experience received the three-day refresher training. At least three providers per facility were initially trained, due to resource limitations, which was approximately one-third of the total ANC providers (i.e., facilities averaged nine ANC providers per project reports).

Monthly monitoring data and midline qualitative findings showed that it was difficult for the few trained staff to conduct all the G-ANC meetings. By endline; however, facilities resolved this by supporting experienced G-ANC facilitators to conduct on-the-job training (OJT) and providing mentorship for other ANC providers who didn’t receive the training. The mentorship and OJT helped existing and new ANC staff learn to facilitate the G-ANC meetings. By endline, mentorship continued at most facilities, and mentored staff reported confidence in facilitating G-ANC meetings. Most providers who were hesitant at midline about adopting G-ANC as the predominant model, due to limited formal training, felt comfortable running the group meetings at endline.

> “For me, I’m not really well-equipped with what I’m supposed to do, but I’m just doing it, I’ve done this on-job training which is going on but not like I went to the training. There is some documentation that I’m not really conversant. With.” (KII-LMVF-HW-02) – midline
>
> “Currently, a good number of us are doing it the right way so we don’t have controversies on that, so currently we are not badly off.” (KII-LMVF-HW-01) – endline

G-ANC as the predominant model was generally perceived to be feasible once most providers were trained and gained experience over time. Initially, trained HCPs were not as confident in facilitating meetings; however, this changed over time due to increased familiarity with G-ANC and experience in running multiple cohorts.

Providers and county health managers reported at midline and endline that ANC staff shortages remained a persistent challenge. Leave days, staff transfers and attrition affected the availability of adequate ANC staff to facilitate G-ANC meetings (e.g. having at least two staff per G-ANC meeting). Some healthcare providers describe limited numbers of staff and high workloads; similar sentiments were echoed by facility staff during monthly monitoring visits.

> “The main challenge we have is in terms of staffing, in addition to being few, sometimes we have staff transfers and changeovers, and that has been the main challenge. You also find that when staff is moved from other departments to the MCH, they take time to pick up while some may not be interested in G-ANC.” (KII-SCHO-CL-01) – midline
>
> “It has affected us because of the workload, if I can say, mm… because we are having so many mothers.” (KII-HVF-HW-02) – endline

#### 1.2 Infrastructure and supplies

Infrastructure and supplies affected facilities’ adoption of G-ANC as the predominant model in all facility types. Most facilities had limited space in the ANC clinic to conduct G-ANC meetings, especially facilities with larger group/cohort sizes and those running more than one meeting a day. Facilities reorganized wards and used other spaces such as the boardrooms and facility grounds. Seven of the 12 facilities could not manage within existing space and were provided large meeting tents.

> “It has also helped to decongest the MCH (Maternal and Child Health) clinic, because most of the time we are holding the groups outside [in] the tent, so we are creating space for other clients inside the MCH, and the tents where there is a partition, serving them from there and we allow them to go home, so it has even relieved the congestion in the MCH.” (KII-SCHO-CL-01) – midline
>
> “Now, we have changed our ward to become the group G-ANC center where we normally do it.” KII-LMVF-HW-02 – endline

As LMVF and HVF facilities increased enrollment into G-ANC, they needed additional materials such as automated BP machines and G-ANC facilitation materials, provided by the study to cater for concurrent individual and group ANC. Also, small recurrent costs were difficult to manage from the facility or county budgets (such as replacement batteries for the BP machines or scales; new dry-erase markers used with the self-assessment cards), which highlighted issues of feasibility and sustainability.

> “In the past, the materials for teaching the mothers were not as they are now … they have provided us with weighing scales and they provided us with blood pressure machines and thermo-guns (thermometer) among others. Also participation books for the one who is teaching them, who is giving them the health talks, and also the mothers have and they can see it real. So, I think they have improved when I compare with the ones when we started before.” (KII-LMVF-HW-02) – midline

Most facility staff wanted to provide refreshments at the end of each meeting because they were included in the G-ANC model introduced in the 2016-2018 trial. Refreshments however were not part of the predominant model intervention, which was designed to be more sustainable with county resources. All facilities managed to provide snacks, often porridge already being prepared by the facility for distribution within the wards, at G-ANC meetings. Costs were covered by the facility management using the funds generated from the Linda Mama program. This income was generated when pregnant women registered at the facility into the national health scheme, which then reimburses facilities for waived user fees and covered services (e.g., ANC lab profile, preventative medications routinely given during ANC).

> “Linda Mama funds, the first priority is a snack for those mothers, we have inculcated it into the facilities system if you are preparing maybe a cup of porridge for your three in-patient clients, then add half a kilogram of flour and prepare porridge for those mothers coming for the group ANC, and that is how we have managed, otherwise initially it was a bit difficult, the [implementing] partner was supporting but we reached a point we realized we have to learn also a way of sustaining ourselves.” (KII-HVF-SCHO-01) – midline

#### 1.3 Facility G-ANC meeting scheduling

Facilities adopted varying strategies for scheduling G-ANC meetings for multiple cohorts running simultaneously. In LMVFs, G-ANC meetings took place on market days when many women come into town to buy and sell. In HVFs, these days were intentionally avoided to balance the flow of women coming into the facility. Another facility strategy was to schedule G-ANC on specific days when trained staff were available to implement the meetings and maximize efficiency.

> “You find in most of the facilities, the day when there is group ANC they make sure the staff are adequate, and then some facilities have come up with a shift, you find the MCH clinic for the children, for immunization and postnatal check-up they have fixed them on certain days so that they have the group ANC and the staff has time to spend with the mothers.” (KII-SCHO-CL-01) – midline
>
> “For example, last week we did not have a trained staff on group antenatal that was on Thursday and we had a group, so the lessons did not take place so whoever was there was also busy and she just gave them the date to come back for the next meeting.” (KII-HVF-HW-01) – midline

#### 1.4 Penetration – cohort formation, enrollment, retention

##### 1.4.1 Cohort formation: numbers, type

Feasibility of the predominant model was assessed based on the numbers of cohorts that study facilities were able to form. The expected number of cohorts formed monthly per facility was estimated based on the recommended maximum group size of 15 women per cohort and the average number of ANC1 clients per month (e.g., a facility with 20 ANC1 clients per month would be expected to form one new cohort per month).

The expected number of cohorts formed per facility ranged from 1-11 per month, totaling 53 per month. Overall, 43% of the expected number of cohorts were formed. Seven of the 12 facilities (57%) did not form the expected number of cohorts, with a monthly average of 22 cohorts formed Table 2. Five of 12 facilities formed >65% of expected cohorts (overall range 16-100%).

**Table 2:** Numbers and types of G-ANC cohort formed in 12 facilities in Machakos County (March 2022–November 2023, 21 months) (Data Source: Facility G-ANC & ANC Registers; ICRHK, 2024)

| **Study facilities, in ascending order by ANC1 caseload** |  | **ANC1 caseload during implementation<sup>\*</sup>** |  | **Number of cohorts formed** |  |  | **Cohort type** |  |  |  |
|  |  |  |  |  |  |  | **Unabridged<sup>\*\*\*</sup>** |  | **Abridged<sup>\*\*\*\*</sup>** |  |
| **Type** | **Facility** | **Total** | **Avg per month** | **Expected<sup>\*\*</sup>** | **Actual** | **% of expected** | **#** | **%** | **#** | **%** |
|---|---|---|---|---|---|---|---|---|---|---|
| LMVF | Facility 1 | 393 | 19 | 21 | 15 | 71% | 14 | 93% | 1 | 7% |
|  | Facility 2 | 423 | 20 | 21 | 21 | 100% | 19 | 90% | 2 | 10% |
|  | Facility 3 | 430 | 20 | 21 | 19 | 90% | 13 | 68% | 6 | 32% |
|  | Facility 4 | 620 | 30 | 42 | 30 | 71% | 14 | 47% | 16 | 53% |
|  | Facility 5 | 711 | 34 | 42 | 21 | 50% | 18 | 86% | 3 | 14% |
|  | Facility 6 | 812 | 39 | 63 | 34 | 54% | 30 | 88% | 4 | 12% |
|  | Facility 7 | 1232 | 59 | 84 | 32 | 38% | 26 | 81% | 6 | 19% |
| HVF | Facility 8 | 1614 | 77 | 105 | 62 | 59% | 49 | 79% | 13 | 21% |
|  | Facility 9 | 1750 | 83 | 126 | 31 | 25% | 27 | 87% | 4 | 13% |
|  | Facility 10 | 1863 | 89 | 126 | 95 | 75% | 67 | 71% | 28 | 29% |
|  | Facility 11 | 3396 | 162 | 231 | 84 | 36% | 82 | 98% | 2 | 2% |
|  | Facility 12 | 3465 | 165 | 231 | 36 | 16% | 36 | 100% | 0 | 0% |
| **Total** |  | **16,709** | **796** | **1,113** | **480** | **43%** | **395** | **82%** | **85** | **18%** |

\*ANC1 caseload data were abstracted from facility registers each month
\*\*Expected number of cohorts were estimated based on the average monthly ANC1 caseload, expecting approximately 15 ANC1 clients/cohort. Women at ANC1 under 20 weeks GA would be eligible to join a new (unabridged) cohort; those with a later GA at ANC1 would be added to an existing cohort or to an abridged cohort. GA at ANC1 was not abstracted as study data.
\*\*\* Unabridged cohorts begin from Meeting 1 and requires women to be under 20 weeks GA to join. Abridged cohorts after Meeting 1 and should enroll women based on appropriate GA range.

Healthcare providers expressed perceived challenges in enrolling all the ANC1 clients into cohorts. In some cases, providers noted colleagues were not adhering to the cohorting guidance, such as not using GA to assign to the rightful cohort and exceeding enrollment over 15 women per cohort. Some facilities used technology (e.g., existing computer-based system for ANC data) to ease the enrollment process.

> “Here we see like 200 mothers in a month. So you can imagine putting 200 mothers in cohorts, a cohort can have like 25 to 30 mothers. So I can say it is good but it’s a bit tiresome on our side and I’m not sure if we can manage.” (KII-LMVF-HW-01) – midline
>
> “We are using a computerized system for allocating our clients. We go to the computer and sort them according to their gestation age so that you can allocate them the groups.” (KII-LMVF-HW-02) – midline

Per the model, each cohort enrolled women at 16-20 weeks GA and should complete seven meetings. During implementation, study facilities reported many women were coming for their first ANC visit later than 20 weeks GA and were being enrolled into existing cohorts, if there was room available up to the maximum cohort size. To increase enrollment of mothers starting later in pregnancy for ANC, county management allowed a new type of cohort was created. “Abridged cohorts” started after Meeting 1 and enrolled women based on GA (e.g., a new cohort would start from Meeting 2 and enroll women at 20-24 weeks GA; another new cohort would start from Meeting 3 and enroll women at 24-28 weeks GA). Abridged cohorts therefore conducted less than seven meetings. Of the total 480 cohorts formed, 395 (82%) were unabridged, and 85 (18%) were abridged Table 2. The proportion of unabridged cohorts by facility ranged from 47-100%. Three of the 12 facilities (1 LMVF and 2 HVF) formed the highest numbers of abridged cohorts. Some facilities opted to merge or split cohorts depending on the number of women enrolling for the group model, but these changes were not documented clearly by facility staff in the G-ANC cohort trackers so could not be analyzed or reported.

> “Facility 8 has big numbers because even we have reached a point we usually have to split cohorts because they may start a cohort with only fifteen mothers for example and they continue they become thirty-something so you have to split that cohort …but at [this facility] the numbers are few at the same time they will come mostly after ten weeks in most cases.” (KII-SCHO-CL-03) – midline

##### 1.4.2. Registration (enrollment) of ANC clients into G-ANC cohorts

Feasibility of the predominant model was further assessed based on the facility’s ability to enroll a high proportion of ANC1 clients into G-ANC. Enrolling women into G-ANC appeared feasible for most facilities, though some facilities reported difficulty in record-keeping and pre-enrollment screening.

> “Like here we are five nurses, and two have no interest with G-ANC, when you place them there (in sessions) you get a lot of mess, especially with records. Those who have been trained I think are okay, but those mentored on the job have been a challenge for us, I think they should also be officially trained, maybe it will work.” (KII-HVF-HW-02) – midline

Providers at study facilities offered G-ANC to all ANC1 clients based on GA and confirmed they would return for subsequent ANC visits before listing women in an appropriate G-ANC cohort. G-ANC cohort trackers were designed to capture when women joined a cohort after Meeting 1 (i.e., from which meeting), but data were incomplete and therefore not reported. No data were collected on the numbers of women who declined to participate in G-ANC.

Overall, of the 16,709 ANC1 clients recorded in facility ANC registers, 71% (n=11,834) were enrolled in a G-ANC cohort Table 2. Nine of the 12 facilities were able to enroll 70% or more of ANC1 clients, and four facilities enrolled 90% or more (range 20-107% for all facilities). There was no discernible enrollment trend by ANC1 caseload volumes (i.e., LMVF vs. HVF) Table 3.

**Table 3.** G-ANC enrollment and attendance in 12 facilities in Machakos County (March 2022–November 2023, 21 months) (Data Source: Facility ANC Registers, G-ANC intervention register; ICRHK, 2024)

| **Study health facilities** |  | **Total ANC1 caseload** | **Enrollment in G-ANC** |  | **Attendance** |  |  |  |  |  |  |
|  |  |  |  |  | **Any 1 meeting** |  |  | **Any 3 meetings\*\*** |  | **All 7 meetings\*\*\*** |  |
| **Type** | **Health facility (low to high ANC1 caseload)** |  | **Total\*** | **% ANC1 enrolled in G-ANC** | **#** | **% of ANC1 clients** | **% of women enrolled** | **#** | **% attended G-ANC (i.e., any 1 meeting)** | **#** | **% attended G-ANC** |
|---|---|---|---|---|---|---|---|---|---|---|---|
| LMVF | Facility 1 | 393 | 274 | 70% | 268 | 68% | 98% | 119 | 30% | 10 | 3% |
|  | Facility 2 | 423 | 381 | 90% | 351 | 83% | 92% | 136 | 32% | 18 | 4% |
|  | Facility 3 | 430 | 365 | 85% | 224 | 52% | 61% | 186 | 43% | 11 | 3% |
|  | Facility 4 | 620 | 455 | 73% | 294 | 47% | 65% | 71 | 11% | 5 | 1% |
|  | Facility 5 | 711 | 468 | 66% | 380 | 53% | 81% | 131 | 18% | 9 | 1% |
|  | Facility 6 | 812 | 639 | 79% | 610 | 75% | 95% | 230 | 28% | 12 | 1% |
|  | Facility 7 | 1,232 | 685 | 56% | 566 | 46% | 83% | 149 | 12% | 25 | 2% |
| HVF | Facility 8 | 1,614 | 1,722 | 107% | 1,463 | 91% | 85% | 332 | 21% | 23 | 1% |
|  | Facility 9 | 1,750 | 1,626 | 93% | 1,149 | 66% | 71% | 516 | 29% | 42 | 2% |
|  | Facility 10 | 1,863 | 1,802 | 97% | 1,541 | 83% | 86% | 215 | 12% | 7 | 0% |
|  | Facility 11 | 3,396 | 2,716 | 80% | 2,403 | 71% | 88% | 344 | 10% | 11 | 0% |
|  | Facility 12 | 3,465 | 701 | 20% | 678 | 20% | 97% | 424 | 12% | 76 | 2% |
|  | **TOTAL** | **16,709** | **11,834** | **71%** | **9,927** | **59%** | **84%** | **2,853** | **17%** | **249** | **1%** |

\*Enrolled=name listed in the cohort tracker; \*\* Attended any 3 meetings is a proxy for ANC4 (i.e., ANC1+ 3 meetings); \*\*\* Attended all 7 meetings is a proxy for ANC8 (i.e., ANC1+ 7 meetings)

##### 1.4.3 Cohort completion: numbers, type

The majority (393/480, 82%) of cohorts were created as unabridged, i.e., starting from Meeting 1 Table 2. Unabridged cohorts were primarily formed at three facilities.

Fig 1 presents cohort completion status by cohort type. Overall, 43% of cohorts were completed as planned (38% unabridged, 5% abridged), 40% were not completed (31% unabridged, 9% abridged), and 16% (13% unabridged, 3% abridged) were still active as of November 2023 (percentage rounded off). Unabridged cohorts were completed more frequently than abridged: 46% of all unabridged were completed, vs. 30% of all unabridged cohorts. LMVFs had a slightly higher proportion of cohorts completed (79/172, 46%), compared to HVFs (129/316, 41%), noting one HVF recorded the highest number of incomplete abridged cohorts (24/28). See Supplemental Table S-1 for details by facility. Supplemental Fig S-1 presents distribution of cohorts based on the total numbers of meetings, which illustrates 86% of cohorts had ≥3 or more meetings (i.e., would enable women who attended all to achieve ANC4) and 38% of the cohorts had enough meetings for women to attend up to ANC8.

**Fig 1.**
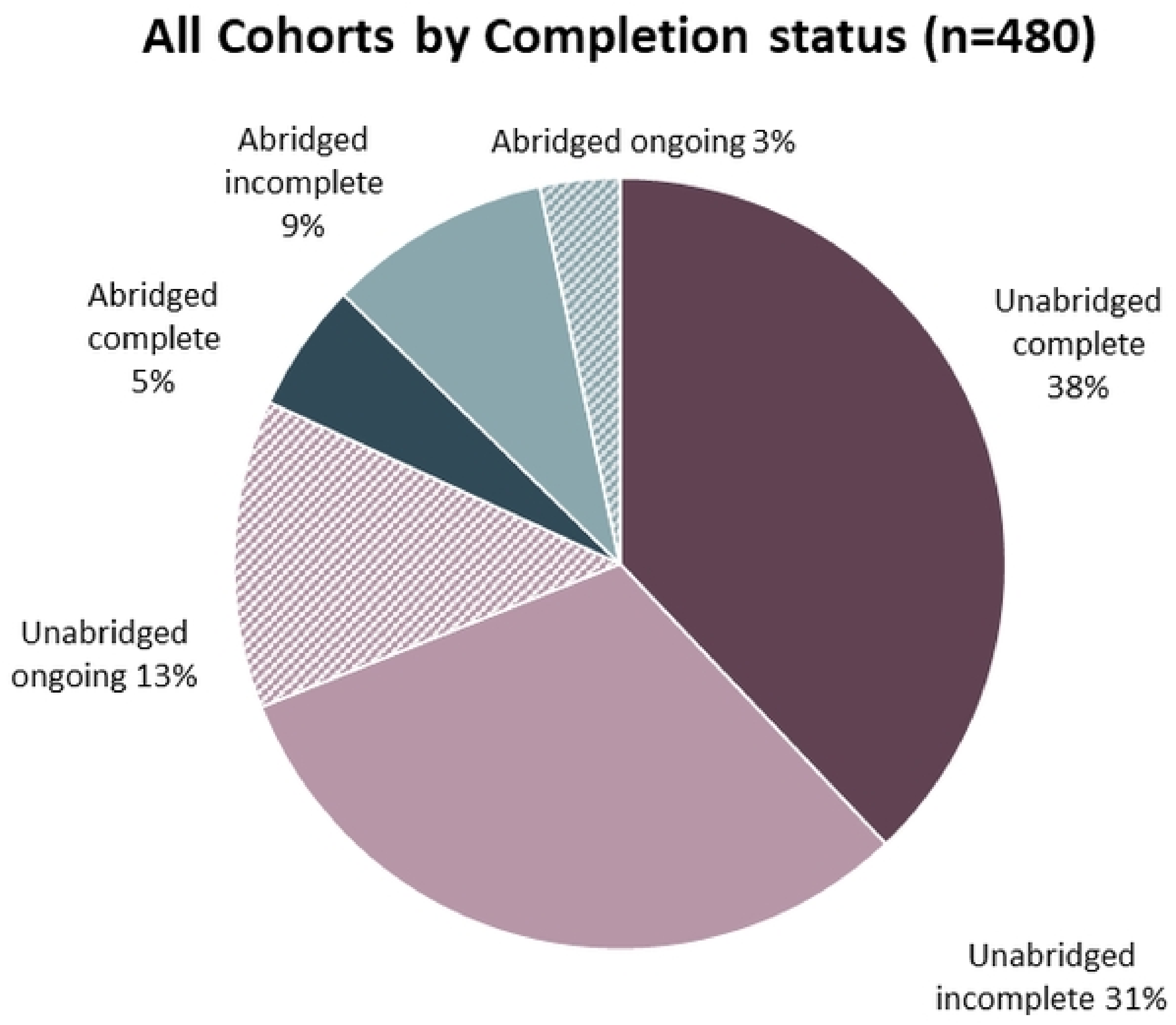
Cohorts (n=480) by type (unabridged, abridged) and completion status (completed, incomplete, still active) for all 12 study facilities in Machakos County, Kenya (March 2022– November 2023, 21 months) (Data Source: Facility G-ANC Registers; ICRHK, 2024)

|  |  | **Unabridged** |  |  |  |  |  | **Abridged** |  |  |  |  |  | **Total** |
|  |  | Complete |  | Incomplete |  | Ongoing |  | Complete |  | Incomplete |  | Ongoing |  |  |
| Type | Facility | # | % | # | % | # | % | # | % | # | % | # | % |  |
|---|---|---|---|---|---|---|---|---|---|---|---|---|---|---|
| LMVF | Facility 1 | 8 | 53% | 4 | 27% | 0 | 0% | 1 | 7% | 0 | 0% | 2 | 13% | 15 |
|  | Facility 2 | 8 | 38% | 8 | 38% | 3 | 14% | 0 | 0% | 1 | 5% | 1 | 5% | 21 |
|  | Facility 3 | 6 | 32% | 4 | 21% | 3 | 16% | 2 | 11% | 2 | 11% | 2 | 11% | 19 |
|  | Facility 4 | 4 | 13% | 7 | 23% | 3 | 10% | 8 | 27% | 7 | 23% | 1 | 3% | 30 |
|  | Facility 5 | 7 | 33% | 8 | 38% | 3 | 14% | 1 | 5% | 2 | 10% | 0 | 0% | 23 |
|  | Facility 6 | 23 | 68% | 3 | 9% | 4 | 12% | 2 | 6% | 0 | 0% | 2 | 6% | 32 |
|  | Facility 7 | 5 | 16% | 15 | 47% | 6 | 19% | 4 | 13% | 2 | 6% | 0 | 0% | 32 |
| HVF | Facility 8 | 24 | 39% | 18 | 29% | 7 | 11% | 4 | 6% | 6 | 10% | 3 | 5% | 62 |
|  | Facility 9 | 19 | 61% | 5 | 16% | 3 | 10% | 0 | 0% | 0 | 0% | 4 | 13% | 31 |
|  | Facility 10 | 30 | 32% | 24 | 25% | 13 | 14% | 3 | 3% | 24 | 25% | 1 | 1% | 95 |
|  | Facility 11 | 24 | 29% | 46 | 55% | 12 | 14% | 1 | 1% | 1 | 1% | 0 | 0% | 84 |
|  | Facility 12 | 24 | 67% | 7 | 19% | 5 | 14% | 0 | 0% | 0 | 0% | 0 | 0% | 36 |
|  | **Total** | **182** | **38%** | **149** | **31%** | **62** | **13%** | **26** | **5%** | **45** | **9%** | **16** | **3%** | **480** |

### 2. Acceptability

Acceptability of the adoption and ownership of G-ANC as the predominant model was demonstrated through provider motivation, commitment and satisfaction as well as county/sub-county leadership and commitment. Providers’ perceptions of an increased workload created some resistance.

#### 2.1 Provider motivation, commitment, and satisfaction

Interviews with healthcare providers during the midline revealed some level of dissatisfaction with adoption of G-ANC as the predominant model, largely due to a perceived increase in workload.

> “It is always hectic because you find a mother has come for a meeting and she is new so, you find you have to orient that mother you spend a lot of time on that. So, I do not know whether they can do that with many women, I do not know what to do about it because it is hectic and tiresome.” (KII-LMVF-HW-02) – midline

Resistance reduced at endline where benefits were perceived to outweigh the challenges of GANC adoption. Healthcare providers’ motivation to provide G-ANC at their facilities reflected a sense of personal accountability for its adoption and for providing high quality care. Improved facility performance was often expressed as a personal accomplishment.

> “Am actually doing it myself, because it’s a good thing. Knowledge is power. When people have knowledge, they make sound decisions…..So, I champion it because it’s a good idea is a good thing, because it improves the quality of our healthcare generally in society improves the quality of healthcare.” (KII-LMVF-HCP-01) – endline
>
> “With Group ANC I’m satisfied because I feel I have given what this mother really deserves to know. I’m satisfied.” (KII-HVF-HW-002) – endline

Providers expressed a high level of satisfaction with and motivation to continue G-ANC because of its perceived benefits on ANC service delivery through improved relationships with clients, proactive learning, and increased support among providers. Consistent findings were observed in both HVF and LMVF.

> “It’s actually good. Especially on days, you teach people and they’re very active they’re talking, they’re participating. Yeah, it’s good. It’s refreshing.” (KII-LMVF-HW-01) – endline
>
> “Okay, my role in G-ANC is to ensure all the mothers are enrolled in their group and correctly in their cohort…to ensure the staff are available to conduct the groups and also to ensure what is needed is there, and to ensure the group ANC is done as per the guideline.” (KII_LMVF_HW_02) – endline

#### 2.2 County, Sub-County and Facility-level Leadership and Commitment

Sub-county, county, and facility leadership and commitment were integral to adopting G-ANC as the predominant model as described by healthcare providers and county managers. Commitment to G-ANC was noted as active participation, ownership, supervision, coordination and accountability-promoting actions of multilevel managers. Providers and managers felt that county and sub-county leadership championed supportive supervision which mentored providers to maintain G-ANC facilitation quality, as well as ensuring sufficient staffing levels and overcoming facility barriers to running G-ANC.

> “For group ANC, I have three sites, which I directly supervise. However, the other 12 sites work together as a team. (KII-DDNS-CL)”– endline
>
> “The sub-county public health nurse when she saw the way the clients were moving to =facility 8=, she has even introduced it to the smaller facilities, not necessarily in this project, so these nurses are now implementing group ANC even though they are not under the project so that these mothers don’t run away from them to go to =facility 8= level four where G-ANC is implemented, so somehow they have been able to retain their clients” (KII-SCHO-CL-01) – midline

Buy-in from leadership permitted and facilitated necessary facility adjustments such as provision of meeting spaces, re-organization of wards and utilization of Linda Mama funds to help support G-ANC.

> “Like now, we have changed our ward to become the group G-ANC center where we normally do it.” (KII-LMVF-HW-02)– endline
>
> “It has also helped to decongest the MCH (Maternal and Child Health) clinic, because most of the time we are holding the groups outside the tent, so we are creating space for other clients inside the MCH, and the tents where there is a partition, serving them from there and we allow them to go home, so it has even relieved the congestion in the MCH.” (KII-SCHO-CL-01) – midline

### 3. Effectiveness

Effectiveness is reported for G-ANC attendance as well as monthly facility ANC trends for ANC4 and ANC8 for the study period, compared to the baseline period.

#### 3.1 G-ANC attendance and retention

A high proportion of enrolled women attended at least one G-ANC meeting (84%). Attendance by facility ranged from 61-98%, with two facilities performing below average (61% and 65%) (Table 3).

Retention in G-ANC, however, was a challenge for most facilities. A small proportion of women who came to G-ANC attended at least three meetings (17%). Facility retention rates for at least three meetings ranged from 10-43%. Attendance of all seven meetings was 1% overall (facility range 0-4%) with no differences by LMVFs versus HVFs. Healthcare workers reported that many women delivered by Meeting 5, and some women felt too tired in late pregnancy to come for G-ANC meetings. Providers noted that many women came for ANC1 later in pregnancy, so they were added to existing cohorts, but then did not attend many G-ANC meetings. Healthcare providers noted that adding women to existing cohorts was not very feasible and may have detracted from the acceptability for providers as well as women in those cohorts.

> “Now like in the first meeting up to the fourth meeting we don’t have a very big issue but as from the fifth the biggest issue is from meeting five six and seven most of the mothers don’t attend and that is the late stage of pregnancy they tell you I am so tired I can’t make it today, others deliver through cesarean section.” (KII-HVF-HW-01) – midline
>
> “The biggest challenge we have is that most of the mothers are starting their group meetings late. So you find in the first meeting that is 16 to 20 weeks we’re having few mothers, then as the weeks progress you find that in meeting four, many mothers start to join. Since they didn’t attend the first three sessions, we keep on going back teaching them what the others have learned in meeting one and meeting two thus wasting a lot of time.” (KII-LMVF-HW-02) – midline
>
> “Others start their ANC visit very late. And that is very common in ‘this area’, you find somebody comes to the first visit at 36 weeks, when she is supposed to be completing her group ANC, so when she starts very late, she doesn’t have enough time to learn and most of those clients are the ones who end up with complications because they have not gotten enough information, but now for those who have embraced it and those who are listening to the CHVs, because the CHVs are encouraging them to start attending ANC quite early, you find they have really benefited.” (KII-SCHO-CL-01) – midline

#### 3.2 Facility Service Statistics on ANC Coverage

Effectiveness of GANC also was measured by monthly data analysis of aggregate facility ANC register data for ANC1, ANC revisits, ANC4 and ANC8 that compared monthly averages and trends in the baseline period over 12 months (March 2021–February 2022) and the implementation period over 21 months (March 2022–November 2023) for the 12 facilities, by facility type (i.e., LMVF vs. HVF). In aggregate for all 12 facilities, the monthly average number of ANC1 showed a slight, non-significant increase in the implementation period, compared to the baseline period. The monthly average number of ANC revisits increased by 33% in the implementation period, but the difference was not significant (2024.8 vs. 2696.3 p=0.372). Together, the monthly average of total ANC caseload (i.e., ANC1 plus ANC revisits) increased by 30%, but also was not statistically significant. (Table 4). Nine of the 12 health facilities recorded significant increases in ANC revisits, and seven of the 12 recorded significant increases in total ANC caseload. (Fig 3; Supplemental Table S-2 presents data analysis by facility).

**Fig 3:**
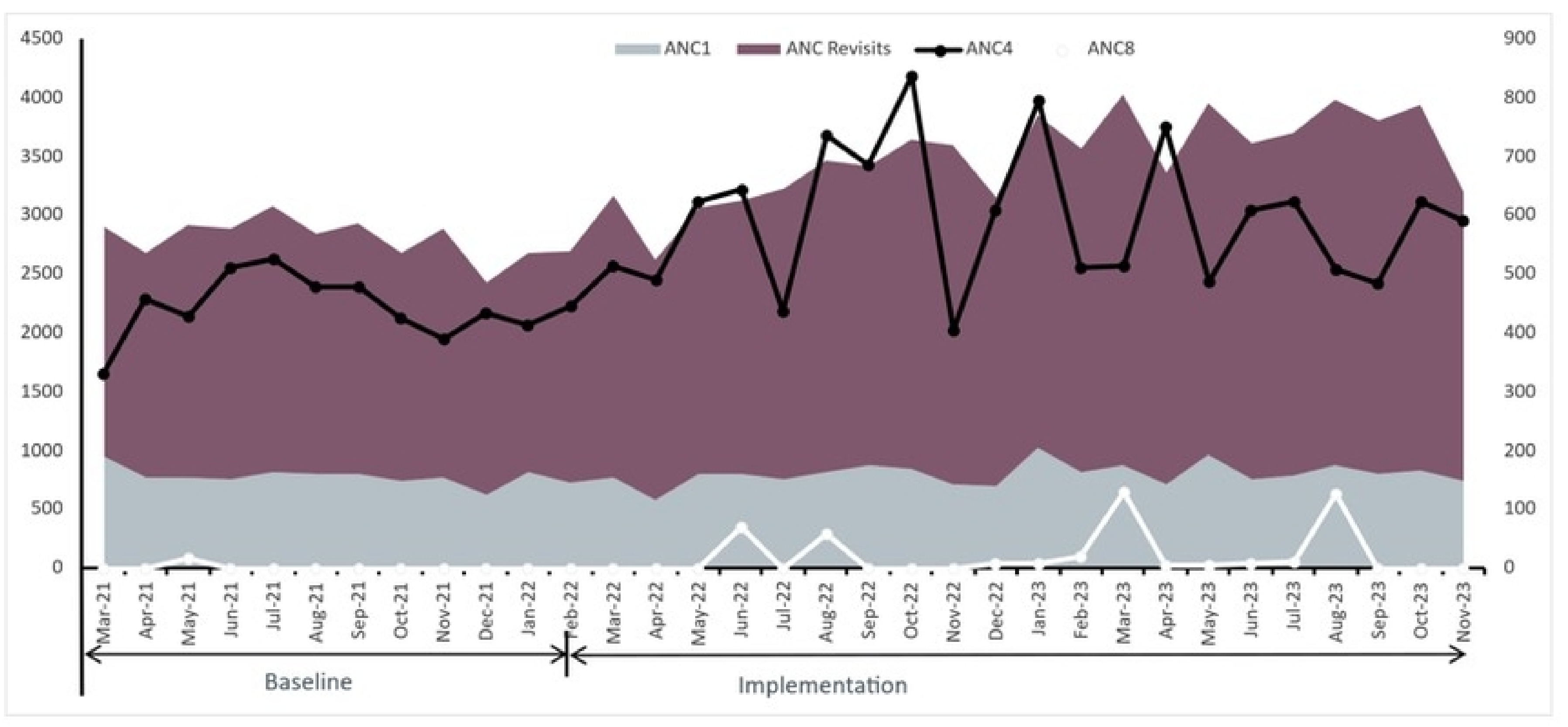
Monthly ANC caseload trends for ANC1 and ANC revisits (i.e., ANC2-8), abstracted from ANC registers from 12 study facilities, March 2021–November 2023, Machakos County, Kenya (data source ICRHK, 2024)

**Table 4.** Comparative monthly average of ANC visits between baseline period (March 2021-Feb 2022) and the implementation period (March 2022-November 2023) in 12 facilities in Machakos County, Kenya (data source ICRHK, 2024)

|  | **All Study Facilities (n=12)** |  |  |  |  | **Predominant Model Facilities – Low-medium volume facilities (LMVF) (n=7)** |  |  |  |  | **High Volume Facilities (HVF) (n=5)** |  |  |  |  |
|  | **Baseline<br>avg/month** | **Implementation<br>avg/month** | **DiD** | **P-value** | **% change** | **Baseline<br>avg/month** | **Implementation<br>avg/month** | **DiD** | **P-value** | **% change** | **Baseline<br>avg/month** | **Implementation<br>avg/month** | **DiD** | **P-value** | **% change** |
|---|---|---|---|---|---|---|---|---|---|---|---|---|---|---|---|
| Visits: |  |  |  |  |  |  |  |  |  |  |  |  |  |  |  |
| ANC1 | 777.2 | 801.9 | 24.7 | 0.9202 | 3% | 31.8 | 31.8 | 0.0 | 0.999 | 0% | 110.9 | 115.9 | 5.0 | 0.846 | 4% |
| ANC Revisits (ANC2-8) | 2024.8 | 2696.3 | 671.6 | 0.3716 | 33% | 80.6 | 98.8 | 18.2 | 0.380 | 23% | 292.1 | 400.9 | 108.9 | 0.131 | 37% |
| Total ANC Caseload (ANC1 + revisits) | 2617.8 | 3410.6 | 792.8 | 0.3939 | 30% | 103.7 | 128.9 | 25.1 | 0.368 | 24% | 378.3 | 501.7 | 123.4 | 0.129 | 33% |
| Outcomes: |  |  |  |  |  |  |  |  |  |  |  |  |  |  |  |
| ANC4 | 443.0 | 593.8 | 150.8 | 0.3528 | 34% | 20.5 | 27.1 | 6.6 | 0.457 | 32% | 60.0 | 80.8 | 20.9 | 0.298 | 35% |
| ANC8 | 1.5 | 21.2 | 19.7 | 0.039 | 1316% | 0.2 | 0.5 | 0.3 | 0.468 | 154% | 0.0 | 3.5 | 3.5 | 0.040 | n/a |

Healthcare providers and managers perceived G-ANC was positively affecting the numbers of ANC revisits and ANC4 clients.

> “It has also improved the fourth ANC visit, because when they are in a group you are almost sure that they will come for their meetings, so the fourth visits are more because we have encouraged the mothers to come. So it has also worked in improving our fourth ANC indicator.” (KII-SCHO-CL-01) – midline
>
> “It is increasing every month you find there are some improvements yeah. Before women used to come for like three or four visits but now you get six, seven and even a small number of eighth visits. But every month as we do reports you realize there is an improvement, they keep on increasing.” (KII-HVF-HW-02) – endline

Healthcare providers reported that some women did not complete all seven meetings within their cohorts due to migration out of the facility catchment area as well as family and work obligations.

> “So you find that if you start a cohort the same number you will not finish with the same number. Being in a cosmopolitan area, you find most of our clients come from [farther sub-counties] then after a while, they will tell you we went back to our home; some are just here because of work, some have visited their husbands here and they will say I have gone back” (KII-HVF-HW-01) – midline

#### 3.3 ANC attendance outcomes: ANC4, ANC8

Overall, the monthly average for ANC4 and ANC8 increased from the baseline period, but only ANC8 was significant (ANC4: 443.0 vs. 593.8, p=0.353; ANC8: 1.5 vs. 21.2, p=0.039). Table 4 shows significant increases in ANC8 were at HVFs and not LMVFs, however the numbers are small.

## Discussion

In this mixed-method research, the adoption of the predominant G-ANC model of service delivery was feasible and acceptable in all 12 facilities, irrespective of their volume/caseloads even though it did not produce the expected high ANC 8 as only 38% of cohorts had all 7 meetings that would enable women to attend up to ANC8. Adoption was enabled by factors such as provider attitude, enthusiasm, and desire to offer quality care. Adoption of G-ANC as the predominant model was highly acceptable at the county level, which can be seen through commitment and ownership at the County, Sub-County, and facility levels. Other studies also denote the importance of commitment and buy-in at the highest level of leadership in ensuring the smooth integration of new models in health system strengthening adaptations [6]. County management ownership was considered an enabling factor. They supported facilities to re-organize wards to create G-ANC meeting spaces and use the Linda Mama funds for G-ANC. Adoption at the facility level was more varied, with some initial hurdles, namely staff resistance and negative attitude at inception, which were overcome over time, as reported in the endline. Running the groups in designated spaces was also viewed as a solution to congestion at the Maternal and Child Health (MCH) clinics by the providers.

Results related to intervention coverage and penetration suggest that most facilities performed well at enrollment. A majority of all ANC-1 clients (71%) were enrolled into cohorts, which appears reasonable given enrollment was voluntary. Enrollment was low in some facilities that screened pregnant women who were only seeking the ANC profile (i.e., planned to receive subsequent ANC from other facilities) and did not enroll them. Other studies have reported similar highlighted challenges in implementing G-ANC within health facilities [5,15]. Uptake was relatively high (84%) among those enrolled, which suggests G-ANC was acceptable to most women.

Retention appears to be the main challenge with the predominant model. Generally, providers perceived G-ANC to be highly effective in retaining women throughout ANC. This finding marries other studies that position G-ANC as a model that positively impacts ANC retention due to positive relational shifts between providers and mothers [4–6]. Retention in G-ANC for any three meetings was surprisingly low at 17%, and tracks with the unexpected lack of significant increase in ANC4. There appear to be a number of factors influencing this outcome.

First, qualitative interviews with providers suggest many clients still come into ANC late, which would affect their ability to join G-ANC from the start, attend three meetings (equivalent to ANC4), or all seven meetings (achieving ANC8). Data on GA at ANC1 were not captured in the study, and are not available in the KHIS. Data were recorded in intervention registers by ANC staff were incomplete, so it is unknown what proportion of women were added to running cohorts, which would indicate they started ANC later in pregnancy. It is possible that a significant proportion of new ANC clients started ANC after 20 weeks GA which would make creating new unabridged cohorts for women at 16-20 weeks GA difficult, as seen with only 43% of the expected number of G-ANC cohorts were formed. It is also possible that staff shortages limited providers’ ability to form more cohorts and conduct those additional meetings, but these challenges were not expressed by providers or health managers at the midline or endline. Also, the finding that 18% of cohorts were abridged suggests providers innovated ways to increase ANC uptake to create special cohorts for late entrants and felt there were enough to form a cohort.

Second, it is encouraging that most cohorts were unabridged (82%), which would offer all seven meetings per the model. Attrition from G-ANC is common at later meetings, due to women giving birth, as previously reported in Kenya and Nigeria, likely due to imprecise gestational age estimation [16]. Qualitative findings suggest women stopped coming in the third trimester, citing fatigue and time constraints. It suggests care-seeking later in pregnancy wanes, and providers may have cancelled meetings when attendance was low. It is also possible that retention was poor because some women did not enjoy G-ANC, or they are not willing or able to come for ANC four or more times, but no data were collected in this study from women about reasons for not continuing in G-ANC. The low ANC8 attendance throughout the study may also suggest that women do not know about the ANC8 recommendation or face barriers to frequent ANC especially later in pregnancy. Demand creation for ANC8 may be needed to complement G-ANC and significant increases were observed for ANC8 at HVFs, which is promising. HVFs are often perceived to have better infrastructure and women nearing their due date usually prefer completing their ANC visits and delivering within HVFs. Adoption at a larger scale in HVFs, especially in hospitals would require some organizational changes related to staff shift schedules, meeting space, and behavior change among providers to manage both individual and group ANC.

The model was perceived as sustainable when the management teams at all levels were supportive. The National Health Insurance Scheme support was integral in sustaining G-ANC by using Linda Mama funds to procure and avail the necessary commodities and supplies.

### Lessons learned

County leadership was instrumental in ensuring buy-in and willingness among facility staff to adopt G-ANC as the predominant model, as well as support adaptation measures to increase enrollment. Assigning supervisors as champions also supported accountability and monitoring measures for increased effectiveness. Rigorous training and mentoring supported troubleshooting where adoption was slow at first, as did training as many providers as possible. Given high workloads, healthcare providers needed on-site support for enrollment and scheduling. This coupled with good coordination among health care providers will improve cohorting procedures, including documentation. Documentation can further be improved with tool integration and refining guidelines to simplify the process.

### Limitations

Various important limitations should be acknowledged. Service delivery documentation data may be incomplete, which may have potentially influenced the study findings. The study focused on the health system perspective on adoption of G-ANC as the predominant model, and not the clients’ perspective. It included client surveys among those attending at least two meetings (not reported in this paper), but not women who stopped attending G-ANC. Findings may have also been impacted by other ongoing county interventions that contributed to the healthcare provider attitudes, facility readiness, and community perceptions of G-ANC.

No data on GA at ANC1 were collected by the study to explore what proportion of new ANC clients came under 20 weeks GA or to assess how late entry into ANC might affect G-ANC enrollment or retention. The study did not enroll individual women and track them through pregnancy. Data was abstracted monthly in aggregate from the intervention cohort registers were analyzed by meeting number. Challenges faced in adopting G-ANC as the predominant model, however center around gestational age data, enrollment and retention.

### Future Research

Further research exploring the implications of adopting G-ANC as a predominant model is needed on how it affects other services as well as care-seeking behavior for women who prefer individual care. While these findings provide additional knowledge into the adoption of a group ANC model within facilities, other comparative studies with controls at the facility factoring facility type, and at group levels, will offer more insights on the impact of a group ANC model on service delivery. Future studies should also investigate the potential strategies to encourage early entry into ANC and retention, including community-level activities. They should also explore women’s perceptions of ANC8 especially early ANC and the more frequent contacts in the third trimester, to understand how best to increase ANC attendance, especially ANC4 and ANC8. Future implementation research should include women’s perceptions and behavior (individual ANC practices), particularly among those who stopped attending G-ANC, to understand if low attendance is related to acceptability of G-ANC or due to other factors influencing care-seeking (such as work, costs, distance and family responsibilities).

## Conclusion

Given the positive findings reported in numerous studies regarding the provision and experience of G-ANC for ANC clients and providers, it is critical to identify effective strategies for offering G-ANC to as many ANC clients as possible. Our findings indicate that offering G-ANC as the predominant ANC model is perceived as feasible, acceptable, and effective by providers and county health managers. However, G-ANC as predominant model was not effective at significantly increasing facility monthly ANC4 and ANC8 coverage at all study facilities. Further exploration is needed on clients’ perspective on G-ANC and ANC care-seeking behaviors, including starting ANC early, the expected number of ANC contacts, and frequent visits in the third trimester, to refine the model to improve feasibility and acceptability.

## Data Availability

De-identified datasets analyzed in the current study are available at https://doi.org/10.6084/m9.figshare.35471095

## Acknowledgements

The authors gratefully acknowledge the time and valued contributions made by the health workers and managers who participated in this study. We also appreciate the Country Health Management team who supported G-ANC implementation in Machakos and shared nuanced insights through their participation in the studies.

## CRediT Author Contributions

MO and SS were involved in conceptualization, investigation, formal analysis, visualization, writing and reviewing. AM and JM were involved with data curation, methodology, investigation and formal analysis. PO, RN, SM, DM, and FM were involved data curation, investigation, supervision, and project administration. AH was involved in funding acquisition and conceptualization. PS and LN contributed to methodology guidance, writing of sections, and reviewing and editing the manuscript.

---

**Supplemental Fig S-1.**
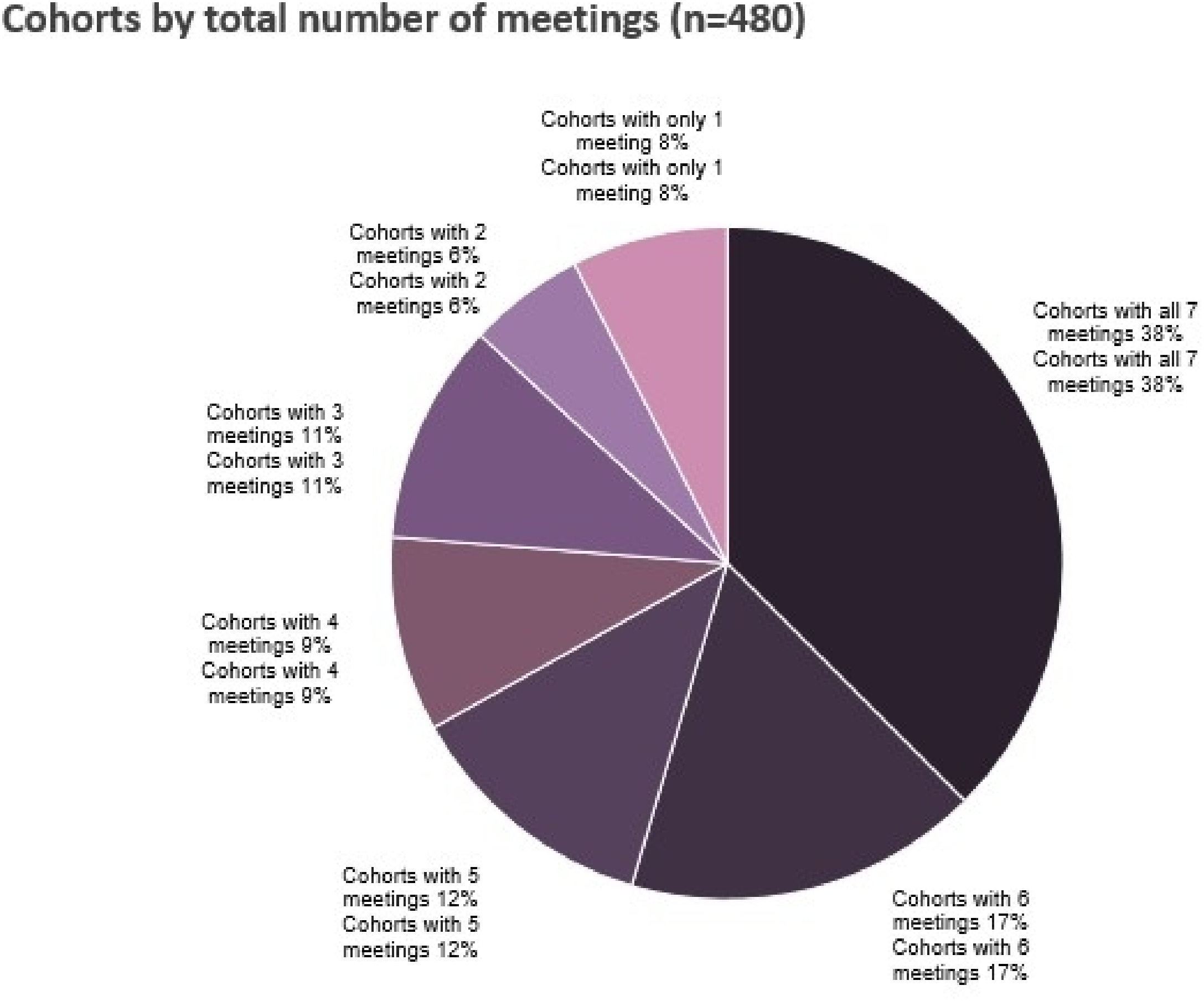
Cohorts by the number of meetings conducted for the 12 study facilities in Machakos County, Kenya (March 2022–November 2023, 21 months) (Data Source: Facility G-ANC Registers, ICRHK, 2024) with data table. Cohort data by type and completion status for the 12 study facilities in Machakos County, Kenya (March 2022–November 2023, 21 months) (Data Source: Facility G-ANC & ANC Registers, and KHIS; ICRHK, 2024)

**Supplemental Fig S-2.**
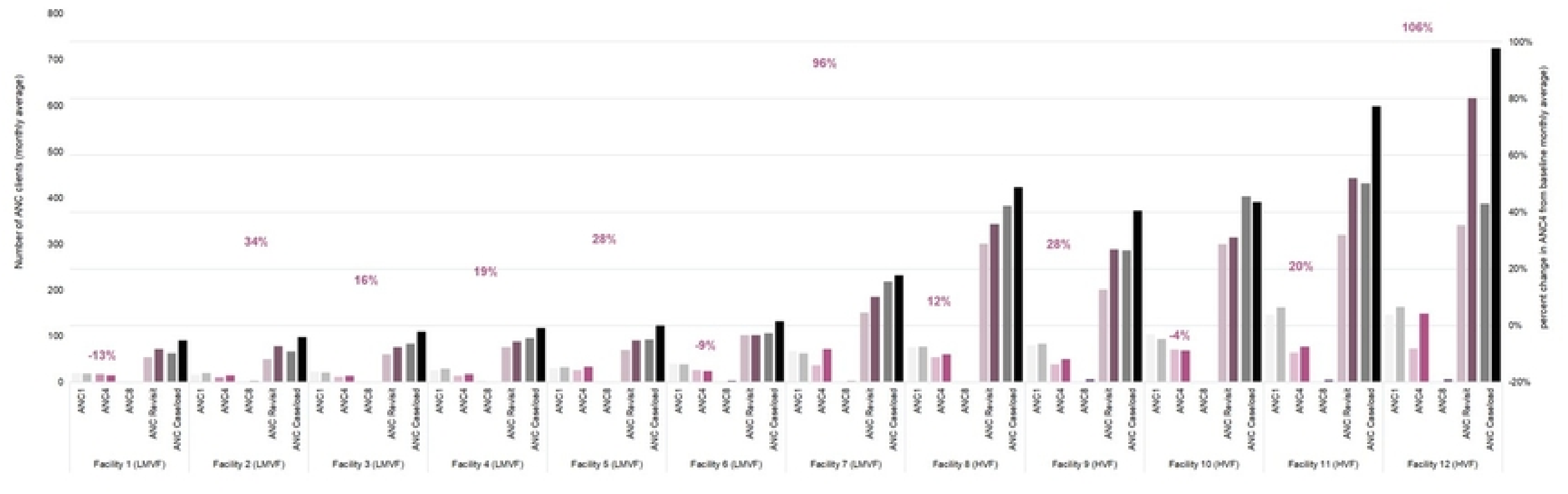
Monthly aggregates for ANC1, ANC 4, and ANC 8 in 12 facilities in Machakos County, Kenya for the baseline period (March 2021-Feb 2022) compared to the implementation period (March 2022-November 2023) (Data Source: ICRHK, 2024)

**S2 Table.**
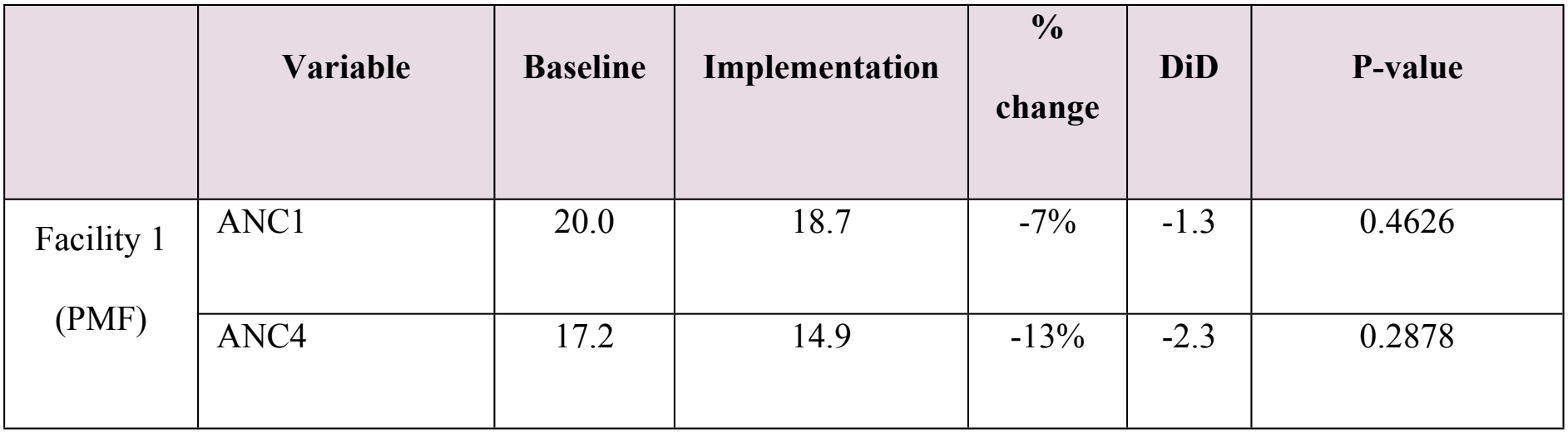
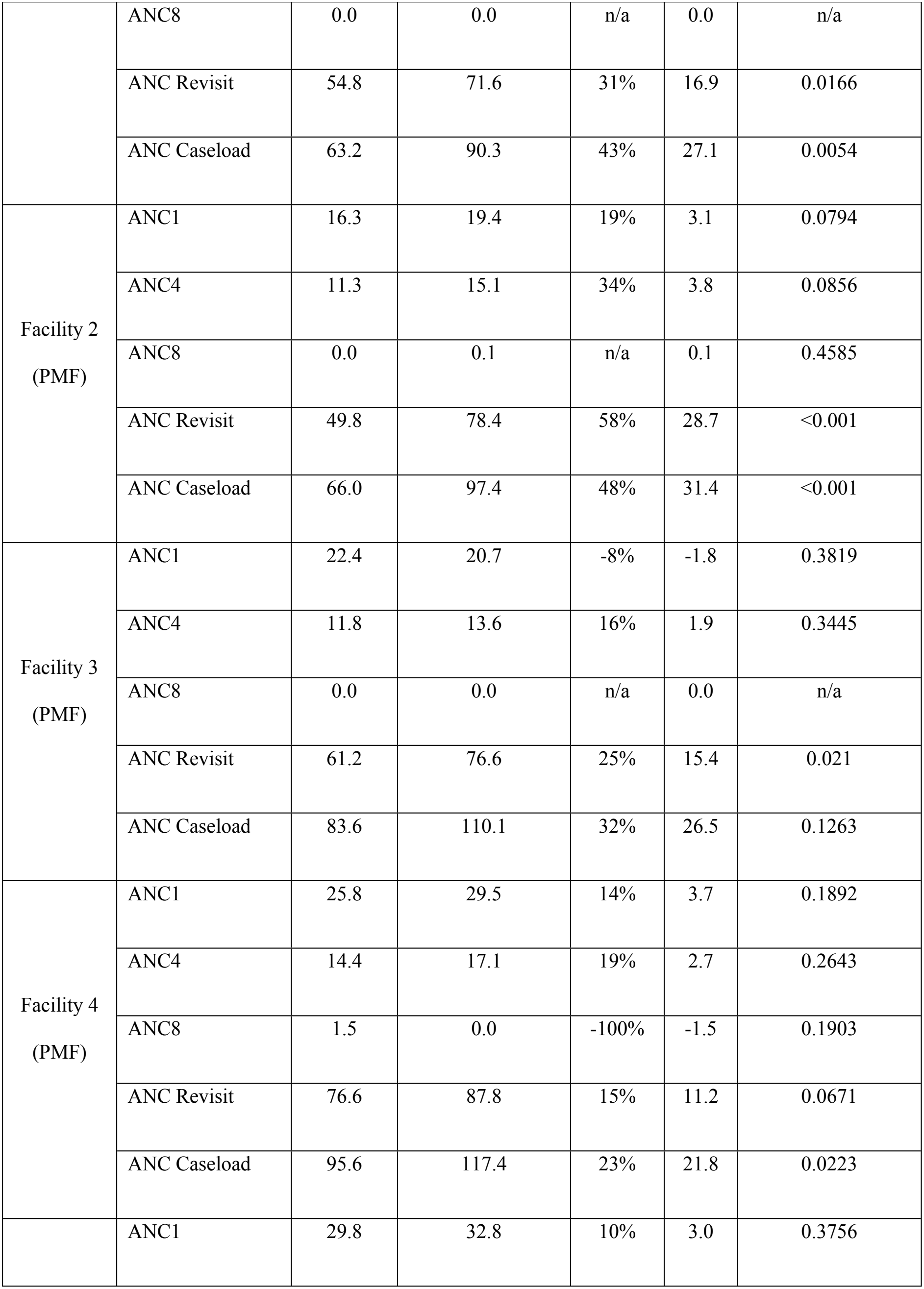
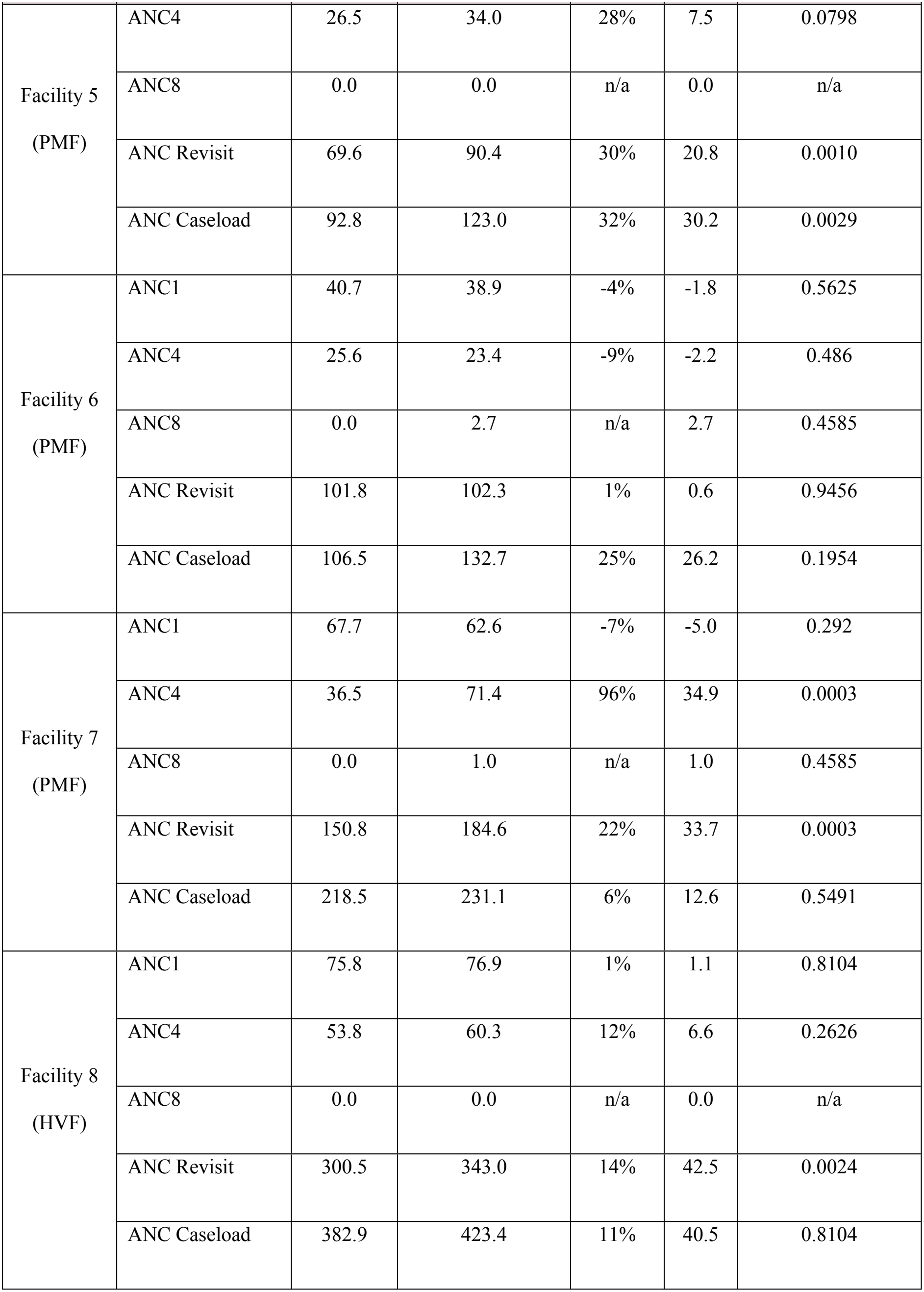
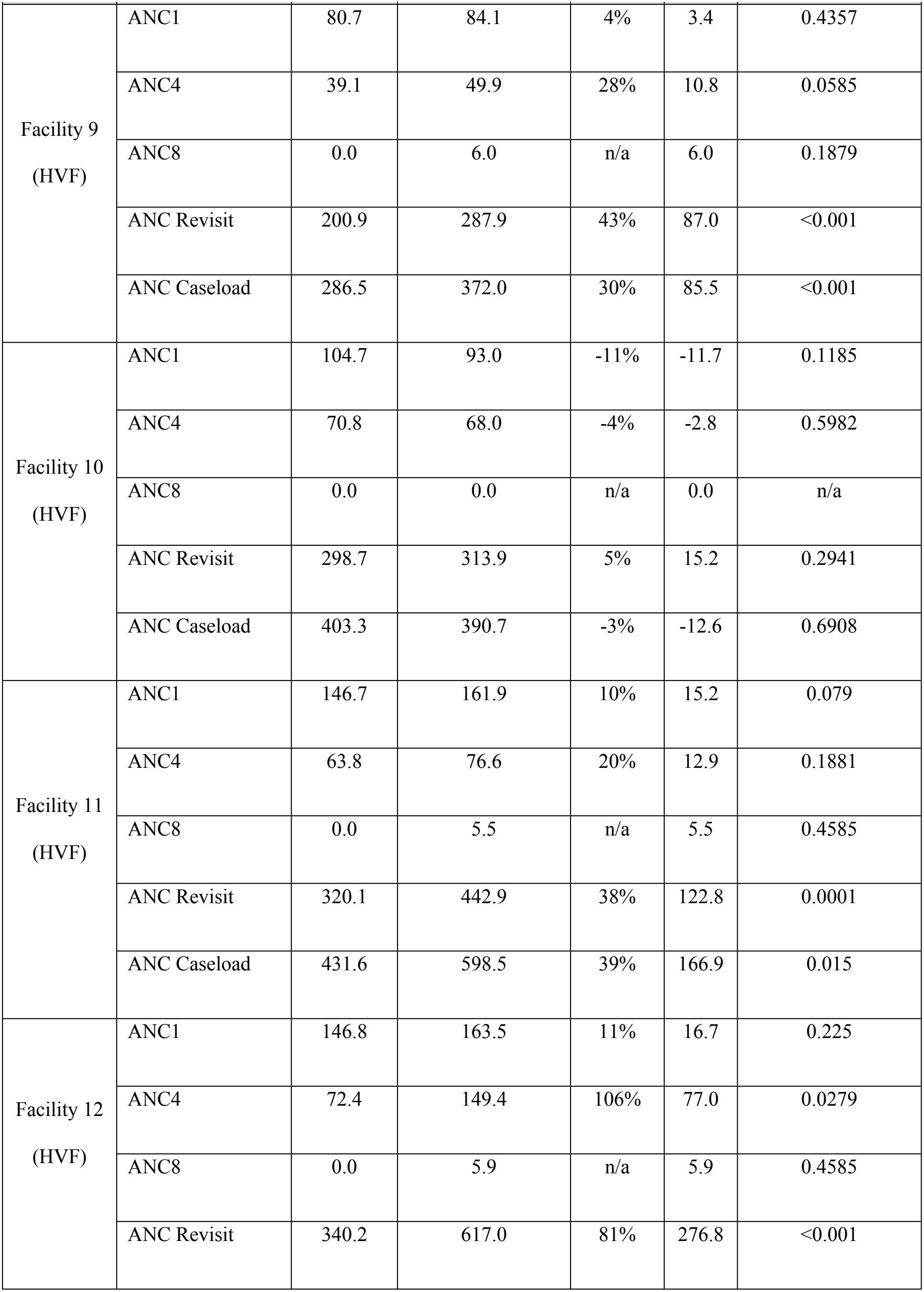
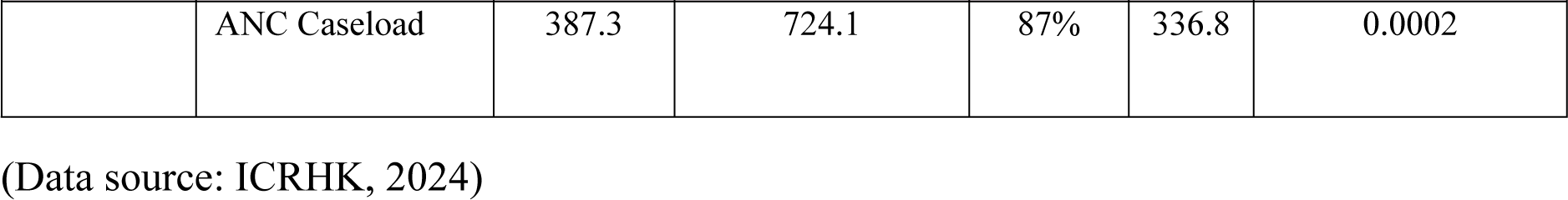
ANC analysis by facility.

|  | **Variable** | **Baseline** | **Implementation** | **% change** | **DiD** | **P-value** |
|---|---|---|---|---|---|---|
| Facility 1 (PMF) | ANC1 | 20.0 | 18.7 | -7% | -1.3 | 0.4626 |
|  | ANC4 | 17.2 | 14.9 | -13% | -2.3 | 0.2878 |
|  | ANC8 | 0.0 | 0.0 | n/a | 0.0 | n/a |
|  | ANC Revisit | 54.8 | 71.6 | 31% | 16.9 | 0.0166 |
|  | ANC Caseload | 63.2 | 90.3 | 43% | 27.1 | 0.0054 |
| Facility 2 (PMF) | ANC1 | 16.3 | 19.4 | 19% | 3.1 | 0.0794 |
|  | ANC4 | 11.3 | 15.1 | 34% | 3.8 | 0.0856 |
|  | ANC8 | 0.0 | 0.1 | n/a | 0.1 | 0.4585 |
|  | ANC Revisit | 49.8 | 78.4 | 58% | 28.7 | <0.001 |
|  | ANC Caseload | 66.0 | 97.4 | 48% | 31.4 | <0.001 |
| Facility 3 (PMF) | ANC1 | 22.4 | 20.7 | -8% | -1.8 | 0.3819 |
|  | ANC4 | 11.8 | 13.6 | 16% | 1.9 | 0.3445 |
|  | ANC8 | 0.0 | 0.0 | n/a | 0.0 | n/a |
|  | ANC Revisit | 61.2 | 76.6 | 25% | 15.4 | 0.021 |
|  | ANC Caseload | 83.6 | 110.1 | 32% | 26.5 | 0.1263 |
| Facility 4 (PMF) | ANC1 | 25.8 | 29.5 | 14% | 3.7 | 0.1892 |
|  | ANC4 | 14.4 | 17.1 | 19% | 2.7 | 0.2643 |
|  | ANC8 | 1.5 | 0.0 | -100% | -1.5 | 0.1903 |
|  | ANC Revisit | 76.6 | 87.8 | 15% | 11.2 | 0.0671 |
|  | ANC Caseload | 95.6 | 117.4 | 23% | 21.8 | 0.0223 |
| Facility 5 (PMF) | ANC1 | 29.8 | 32.8 | 10% | 3.0 | 0.3756 |
|  | ANC4 | 26.5 | 34.0 | 28% | 7.5 | 0.0798 |
|  | ANC8 | 0.0 | 0.0 | n/a | 0.0 | n/a |
|  | ANC Revisit | 69.6 | 90.4 | 30% | 20.8 | 0.0010 |
|  | ANC Caseload | 92.8 | 123.0 | 32% | 30.2 | 0.0029 |
| Facility 6 (PMF) | ANC1 | 40.7 | 38.9 | -4% | -1.8 | 0.5625 |
|  | ANC4 | 25.6 | 23.4 | -9% | -2.2 | 0.486 |
|  | ANC8 | 0.0 | 2.7 | n/a | 2.7 | 0.4585 |
|  | ANC Revisit | 101.8 | 102.3 | 1% | 0.6 | 0.9456 |
|  | ANC Caseload | 106.5 | 132.7 | 25% | 26.2 | 0.1954 |
| Facility 7 (PMF) | ANC1 | 67.7 | 62.6 | -7% | -5.0 | 0.292 |
|  | ANC4 | 36.5 | 71.4 | 96% | 34.9 | 0.0003 |
|  | ANC8 | 0.0 | 1.0 | n/a | 1.0 | 0.4585 |
|  | ANC Revisit | 150.8 | 184.6 | 22% | 33.7 | 0.0003 |
|  | ANC Caseload | 218.5 | 231.1 | 6% | 12.6 | 0.5491 |
| Facility 8 (HVF) | ANC1 | 75.8 | 76.9 | 1% | 1.1 | 0.8104 |
|  | ANC4 | 53.8 | 60.3 | 12% | 6.6 | 0.2626 |
|  | ANC8 | 0.0 | 0.0 | n/a | 0.0 | n/a |
|  | ANC Revisit | 300.5 | 343.0 | 14% | 42.5 | 0.0024 |
|  | ANC Caseload | 382.9 | 423.4 | 11% | 40.5 | 0.8104 |
| Facility 9 (HVF) | ANC1 | 80.7 | 84.1 | 4% | 3.4 | 0.4357 |
|  | ANC4 | 39.1 | 49.9 | 28% | 10.8 | 0.0585 |
|  | ANC8 | 0.0 | 6.0 | n/a | 6.0 | 0.1879 |
|  | ANC Revisit | 200.9 | 287.9 | 43% | 87.0 | <0.001 |
|  | ANC Caseload | 286.5 | 372.0 | 30% | 85.5 | <0.001 |
| Facility 10 (HVF) | ANC1 | 104.7 | 93.0 | -11% | -11.7 | 0.1185 |
|  | ANC4 | 70.8 | 68.0 | -4% | -2.8 | 0.5982 |
|  | ANC8 | 0.0 | 0.0 | n/a | 0.0 | n/a |
|  | ANC Revisit | 298.7 | 313.9 | 5% | 15.2 | 0.2941 |
|  | ANC Caseload | 403.3 | 390.7 | -3% | -12.6 | 0.6908 |
| Facility 11 (HVF) | ANC1 | 146.7 | 161.9 | 10% | 15.2 | 0.079 |
|  | ANC4 | 63.8 | 76.6 | 20% | 12.9 | 0.1881 |
|  | ANC8 | 0.0 | 5.5 | n/a | 5.5 | 0.4585 |
|  | ANC Revisit | 320.1 | 442.9 | 38% | 122.8 | 0.0001 |
|  | ANC Caseload | 431.6 | 598.5 | 39% | 166.9 | 0.015 |
| Facility 12 (HVF) | ANC1 | 146.8 | 163.5 | 11% | 16.7 | 0.225 |
|  | ANC4 | 72.4 | 149.4 | 106% | 77.0 | 0.0279 |
|  | ANC8 | 0.0 | 5.9 | n/a | 5.9 | 0.4585 |
|  | ANC Revisit | 340.2 | 617.0 | 81% | 276.8 | <0.001 |
|  | ANC Caseload | 387.3 | 724.1 | 87% | 336.8 | 0.0002 |

(Data source: ICRHK, 2024)

